# The hidden cost of free care: catastrophic out-of-pocket expenditure for outpatient care at a public tertiary hospital in Pakistan

**DOI:** 10.64898/2026.12.07.26369826

**Authors:** Palwasha Awan, Husoon Ara, Shanzay Awan, Haider Awan

## Abstract

Public hospitals in Pakistan are nominally free, yet patients routinely pay out of pocket for care. We quantified the out-of-pocket (OOP) cost of a single outpatient visit at a major public tertiary hospital. We assessed how the burden is distributed across household income and examined awareness of the facility’s financial-aid programme. In a cross-sectional study at the outpatient department of the Pakistan Institute of Medical Sciences (PIMS), Islamabad, 234 attendees were surveyed on itemized visit costs (medicines, diagnostics, other), total time at the facility, household income and experience, plus in-depth interviews. Income-related inequality was measured with concentration, Gini and Kakwani indices. The share of visits exceeding catastrophic-expenditure thresholds (10% and 25% of monthly income) was computed; and OOP cost was modelled with a gamma (log-link) generalized linear model and median quantile regression, with sensitivity analyses on outliers and time valuation. The median OOP cost of one visit was PKR 8,300 (IQR 4,525–14,300), equivalent to 19% of median monthly household income, and was dominated by medicines (median PKR 5,000) and diagnostic tests (PKR 3,000). A single visit exceeded 10% of monthly household income for 75% of patients and 25% for 36%. Payments were regressive: roughly flat in absolute terms (concentration index +0.08, 95% CI −0.01 to +0.17) but regressive against unequal incomes (Kakwani index −0.105, 95% CI −0.20 to −0.01), with the poorest spending a median 23% of monthly income per visit versus 10% for the richest. Administrative friction was large in time (median 5.5 hours) but minor in money (about PKR 800). Strikingly, 99.6% were unaware PIMS operates a financial-aid programme, and none had applied. A nominally free public hospital visit imposes catastrophic, regressive OOP costs its own financial-protection mechanism fails to reach. Publicizing financial aid and closing medicine and diagnostic supply gaps should be central to the universal-health-coverage agenda.

## Introduction

OOP payment is the most inequitable way to finance health care, because it falls on the sick now of need and bears most heavily on those least able to pay [1,2]. Where OOP spending is high, households are exposed to catastrophic health expenditure and impoverishment, and progress toward universal health coverage (UHC) stalls [2,3,4]. Pakistan is among the countries most exposed: public spending on health has remained around 0.5–0.8% of GDP, OOP accounts for well over half of total health expenditure, and the public hospitals that the poor rely upon are under-resourced and overcrowded [5,6,7].

Public tertiary care in Pakistan is formally free at the point of use. In practice, chronic shortages mean that medicines and diagnostic tests are frequently unavailable in the facility and must be bought privately, so the free visit carries a substantial hidden bill. This cost is rarely measured. The limited patient-cost literature in such settings tends to focus either on inpatient admissions or on the time and transport burden of reaching care [8,9]; the itemized OOP cost of a routine outpatient visit, and its distribution across income, has received little attention. A companion line of work has treated the outpatient encounter as a problem of administrative friction, the waiting and sludge that patients navigate to obtain care [10,11,12,13]; the present study retains that lens but extends it to the full financial cost of the visit.

Measuring that cost matters for two policy reasons. First, if the burden is regressive, a nominally free service may nonetheless deepen inequity, and standard tools from health-financing economics, the concentration index and the Kakwani index, can establish this directly [14,15,16]. Second, most public hospitals, PIMS included, operate a financial-aid or fee-waiver mechanism intended to protect the poor; whether patients know it exists determines whether it can work at all. We therefore set out to (i) quantify the itemized OOP cost of a single outpatient visit; (ii) measure catastrophic expenditure against established thresholds and the regressivity of payments; (iii) model the determinants of cost; and (iv) assess awareness and uptake of the facility’s financial-aid programme.

## Methods and materials

### Study design and setting

We conducted a cross-sectional, mixed-methods study at the outpatient department of the Pakistan Institute of Medical Sciences (PIMS), Islamabad, the federal capital’s principal public tertiary teaching hospital. Participants were recruited between 12 August and 13 September 2026. Reporting follows the STROBE statement for cross-sectional studies [17].

### Target population and participants

Adult outpatients were enrolled by convenience sampling based on availability and willingness to participate, yielding 234 respondents. The quantitative survey was supplemented by seven in-depth interviews that explored the same domains in the patients’ own words.

### Measures

An interviewer-administered questionnaire recorded itemized OOP costs for the visit (amount spent on medicines, on diagnostic tests, and on other visit-related costs such as food and an accompanying person’s transport); the total time spent at the facility from arrival to departure; a self-reported stress score (0–10); awareness and prior use of the PIMS financial-aid / fee-waiver programme; and socio-demographic characteristics (age, sex, education, occupation, monthly household income and first-versus-repeat visit). Household income was recorded in broad bands and treated at band midpoints for analysis.

### Cost and burden definitions

Direct OOP cost per visit was the sum of spending on medicines, diagnostics and other costs (facility registration fees were recorded but were too incompletely reported to use). The economic burden additionally valued the time the visit consumed, pricing total facility time at an imputed household hourly wage (monthly income divided by 30 days and by an eight-hour day). Both were expressed in rupees and as a share of monthly household income. Because the imputed time value is mechanically lower for poorer patients, the share-of-income measure is the more equitable metric of incidence, and we report direct OOP as the primary payment variable, consistent with health-financing convention.

### Statistical analysis

Skewed variables are summarized as medians with interquartile ranges (IQR). Income-related inequality in OOP payments was measured with the concentration index, estimated from the covariance between payments and the fractional rank of household income, and displayed as a concentration curve against the Lorenz curve of income [14,15,16]. The Kakwani index, the concentration index of payments minus the Gini coefficient of income, quantifies progressivity, with negative values indicating regressive financing [14]. Ninety-five per cent confidence intervals for the concentration and Kakwani indices were obtained by bootstrap resampling (2,000 replications). Catastrophic health expenditure was defined as single-visit OOP exceeding 10% and 25% of monthly household income, following the thresholds used for Sustainable Development Goal indicator 3.8.2 and global UHC monitoring [3,4]; because the denominator is monthly rather than annual income and the numerator a single visit, these are measures of per-visit expenditure intensity rather than annualized catastrophic-expenditure incidence, and for repeat attendees they understate the annual burden. The determinants of OOP cost were modelled with a generalized linear model (gamma family, log link), appropriate for right-skewed positive cost data, reporting exponentiated coefficients as cost ratios, and with median quantile regression as a robustness check. Sensitivity analyses winsorized OOP at the 99th percentile and varied the valuation of time. Analyses used Python 3 (pandas, SciPy, stats models). Free-text interview responses were analyzed thematically and used to interpret the quantitative findings.

### Ethical statement

The study was reviewed and granted ethical clearance by the Institutional Ethical Review Committee (IERC) of the Health Services Academy, Islamabad (protocol No. 7-82/IERC-HSA/2022-293; 8 July 2026). Participation was voluntary and written informed consent was obtained from each participant before data collection. The analysis dataset was de-identified before use: all direct identifiers and submission timestamps were removed, and no identifiable participant data were retained.

## Results

### Sample characteristics

The 234 respondents were a median age of 36 years (IQR 26–48); 50.9% were women and 49.1% men. Educational attainment was low: 35.9% could not read or had no formal education, and only 26.5% had studied beyond matriculation. Median monthly household income was PKR 35,000. Four in five patients (80.3%) were repeat attendees. Full characteristics are given in Table 1.

**Table 1.**
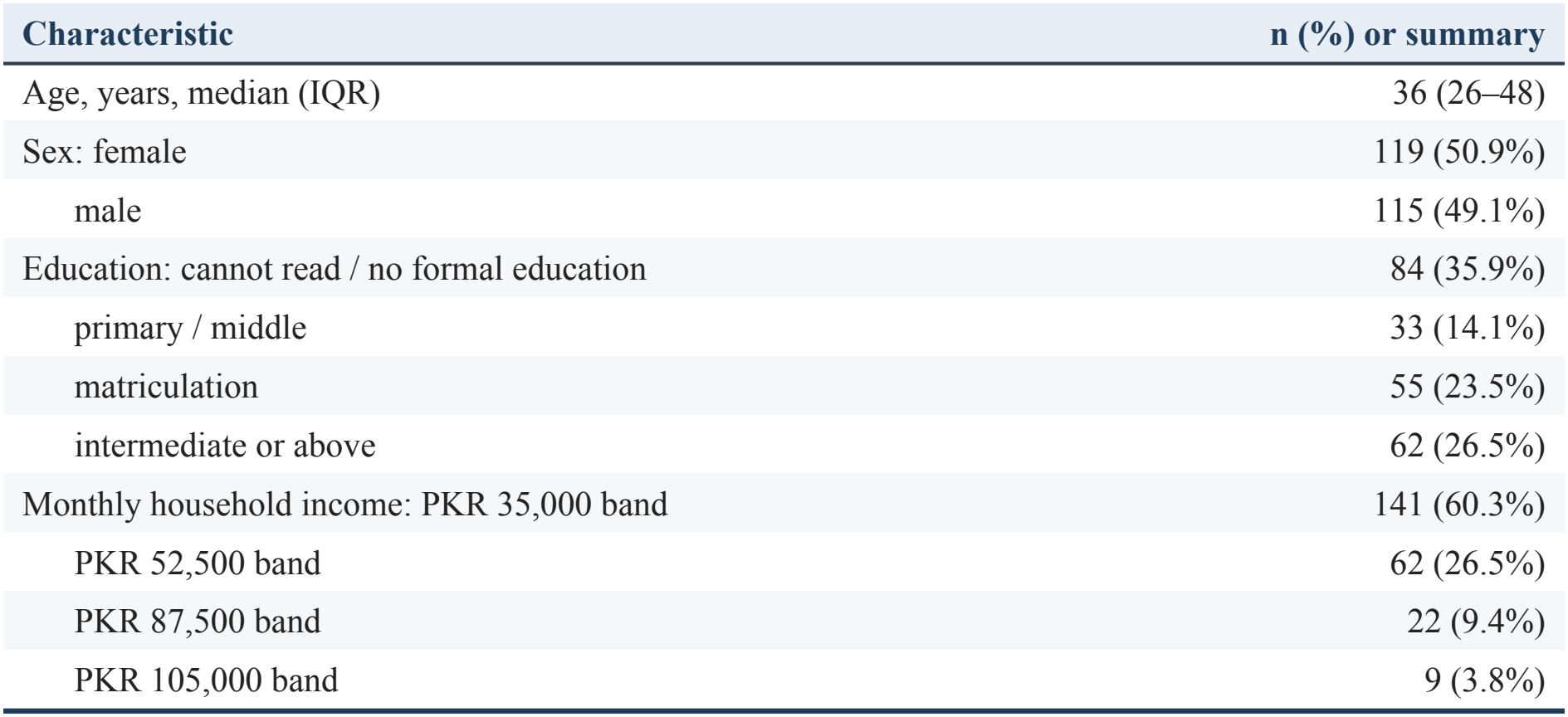
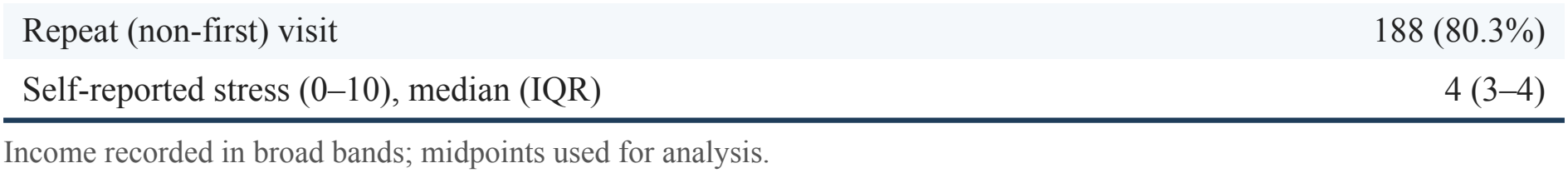
Characteristics of the study sample (N = 234).

### The out-of-pocket cost of a single visit

Despite care being formally free, every patient reported paying out of pocket. The median OOP cost of one outpatient visit was PKR 8,300 (IQR 4,525–14,300; mean 13,017), driven overwhelmingly by medicines (median PKR 5,000) and diagnostic tests (median PKR 3,000), with other costs such as food and an accompanying person’s transport adding a median PKR 1,000 (Table 2, Fig 3). Patients spent a median of 5.5 hours at the facility per visit; valuing that time added only about PKR 800, so the administrative-friction component, though large in hours, was minor in money, and the total economic burden (median PKR 9,102) was dominated by direct medical costs.

**Table 2.** Out-of-pocket cost and time burden of a single outpatient visit.

| **Component** | **Median (IQR)** | **Mean** | **n** |
|---|---|---|---|
| Medicines (PKR) | 5,000 (2,000–8,000) | 7,523 | 231 |
| Diagnostic tests (PKR) | 3,000 (1,500–6,000) | 4,961 | 189 |
| Other costs (PKR) | 1,000 (500–1,750) | 1,583 | 234 |
| Total direct OOP (PKR) | 8,300 (4,525–14,300) | 13,017 | 234 |
| Total facility time (minutes) | 330 (270–330) | 294 | 234 |
| Imputed value of time (PKR) | 802 (729–1,203) | 953 | 234 |
| Total economic burden (PKR) | 9,102 (5,382–15,421) | 13,969 | 234 |
| OOP as % of monthly income | 19.2% | n/a | 234 |

OOP, out-of-pocket. Registration/facility fees recorded but excluded owing to incomplete reporting, so totals are a lower bound on the true cost.

**Table 3.** Income-related inequality in out-of-pocket payments.

| **Metric** | **Estimate (95% CI)** | **Interpretation** |
|---|---|---|
| Gini coefficient of income | 0.187 | Income inequality in the sample |
| Concentration index of OOP | +0.082 (−0.01, +0.17) | Absolute payments broadly flat across income |
| Concentration index of OOP share | −0.063 | Relative burden concentrated among the poor |
| Kakwani index | −0.105 (−0.20, −0.01) | Financing is regressive (significant) |

Indices estimated on band-midpoint income (four bands), which compresses measured income inequality; the regressivity direction is robust to this and to winsorizing cost outliers (sensitivity analyses).

### Catastrophic expenditure

Benchmarked against the thresholds used in global UHC monitoring, the cost of a single visit was catastrophic for most patients. OOP spending on one visit exceeded 10% of monthly household income for 74.8% of patients, 25% for 35.9%, and 40% for 19.2% (Fig 1A, Fig 4). Including the value of time, the corresponding figures rose to 84.2% and 43.6%. Because these compare a single visit against monthly income, and four in five patients attend repeatedly, they understate the annual burden.

**Fig 1.**
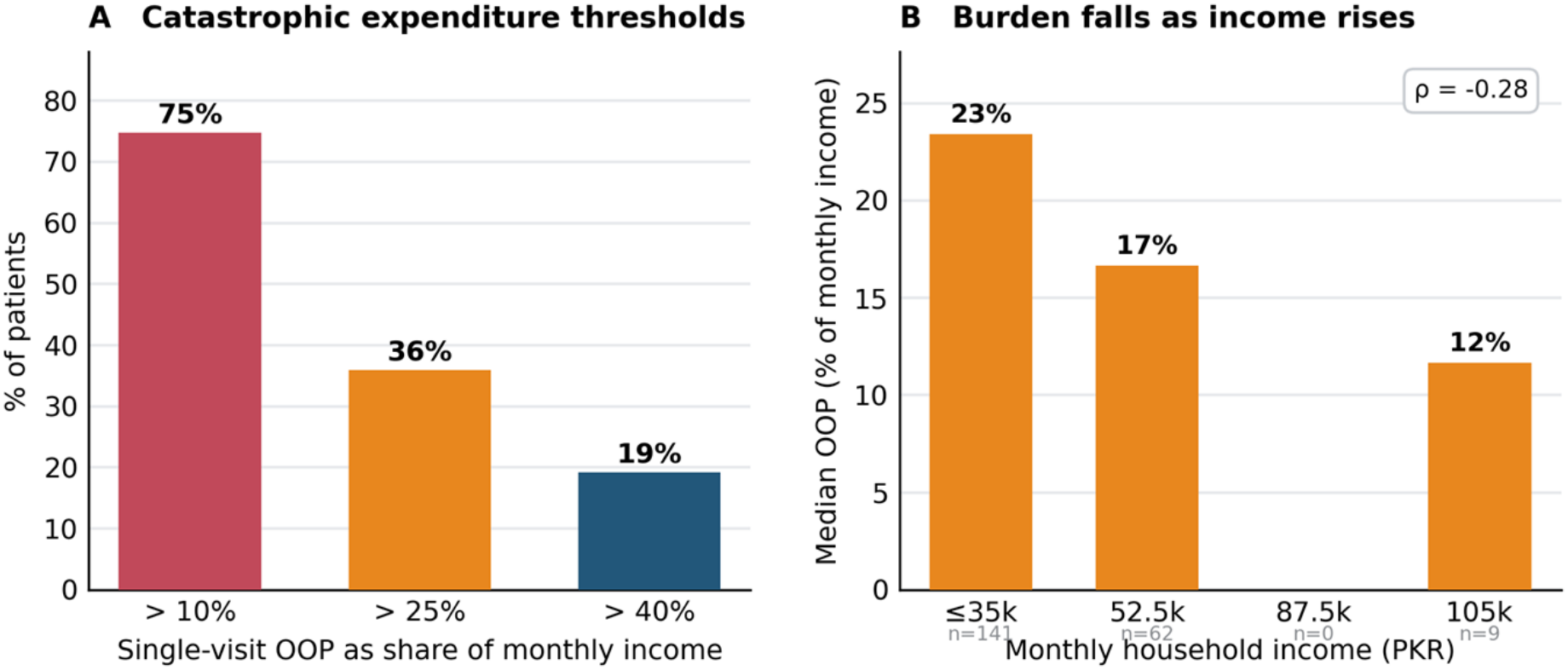
Catastrophic expenditure and its income gradient. (A) Share of single visits whose out-of-pocket cost exceeds 10%, 25% and 40% of monthly household income. (B) Median out-of-pocket cost as a share of monthly income, by income band; the burden falls as income rises (n per band shown).

### Payments are regressive

Absolute OOP spending varied little across income: the concentration index was +0.082 (95% CI −0.014 to +0.173), indicating payments that are, if anything, marginally higher among better-off patients but not significantly so. Relative to income, however, the picture is clearly regressive. The poorest band spent a median of 23.4% of monthly income on one visit, against 10.0% for the highest-income band (Fig 1B; Spearman ρ = −0.19). The Kakwani index, which compares the distribution of payments with the distribution of income, was −0.105 (95% CI −0.20 to −0.01), confirming statistically significant regressive financing: the concentration curve of payments lies closer to the line of equality than the Lorenz curve of income (Fig 2). In other words, because roughly flat charges fall on very unequal incomes, the poor surrender a far larger share of their resources for the same visit.

**Fig 2.**
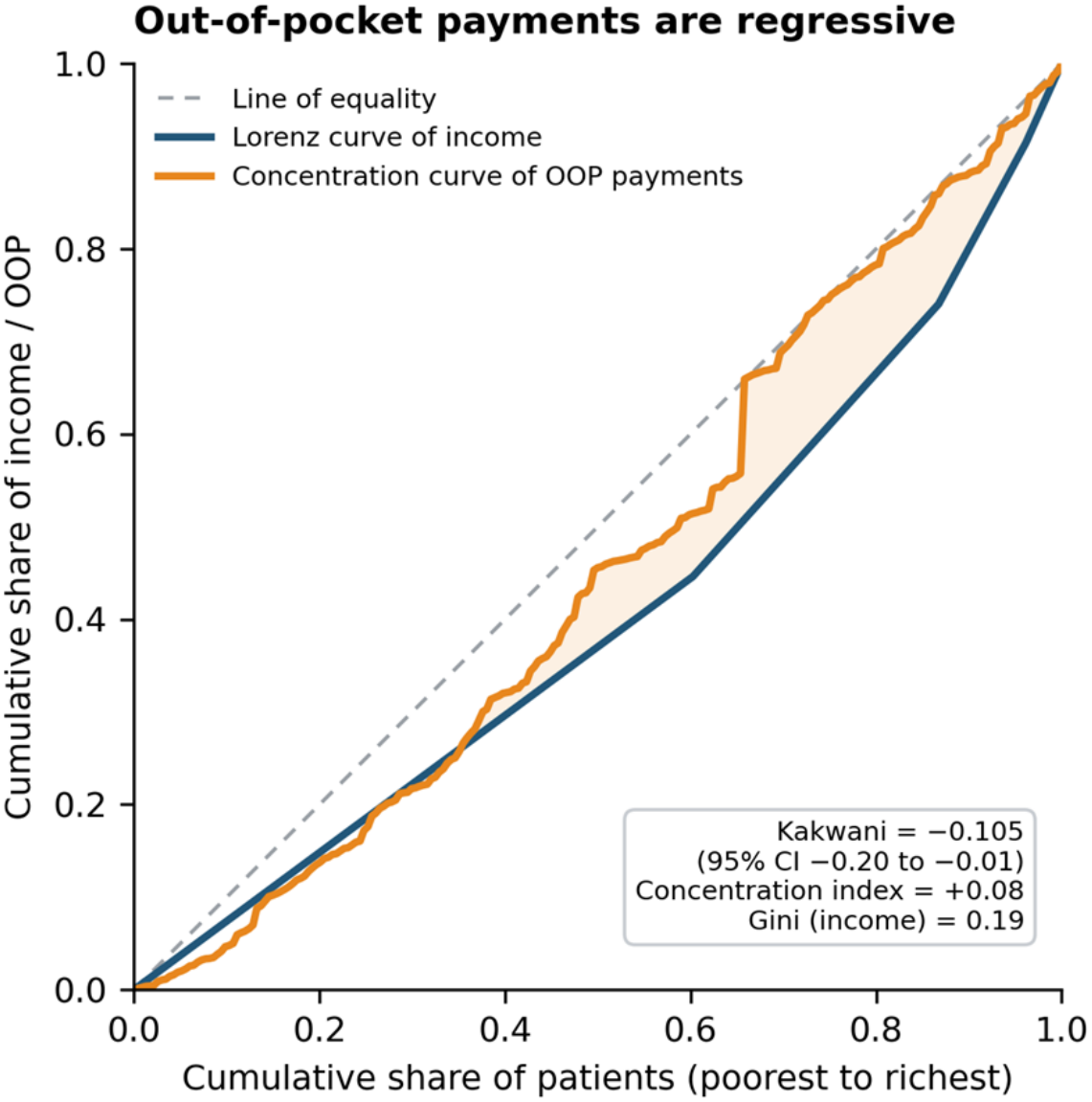
Concentration curve of out-of-pocket payments against the Lorenz curve of income. The payment curve lying above (closer to the diagonal than) the income curve indicates regressive financing; the shaded area is proportional to the Kakwani index (−0.105, 95% CI −0.20 to −0.01).

**Fig 3.**
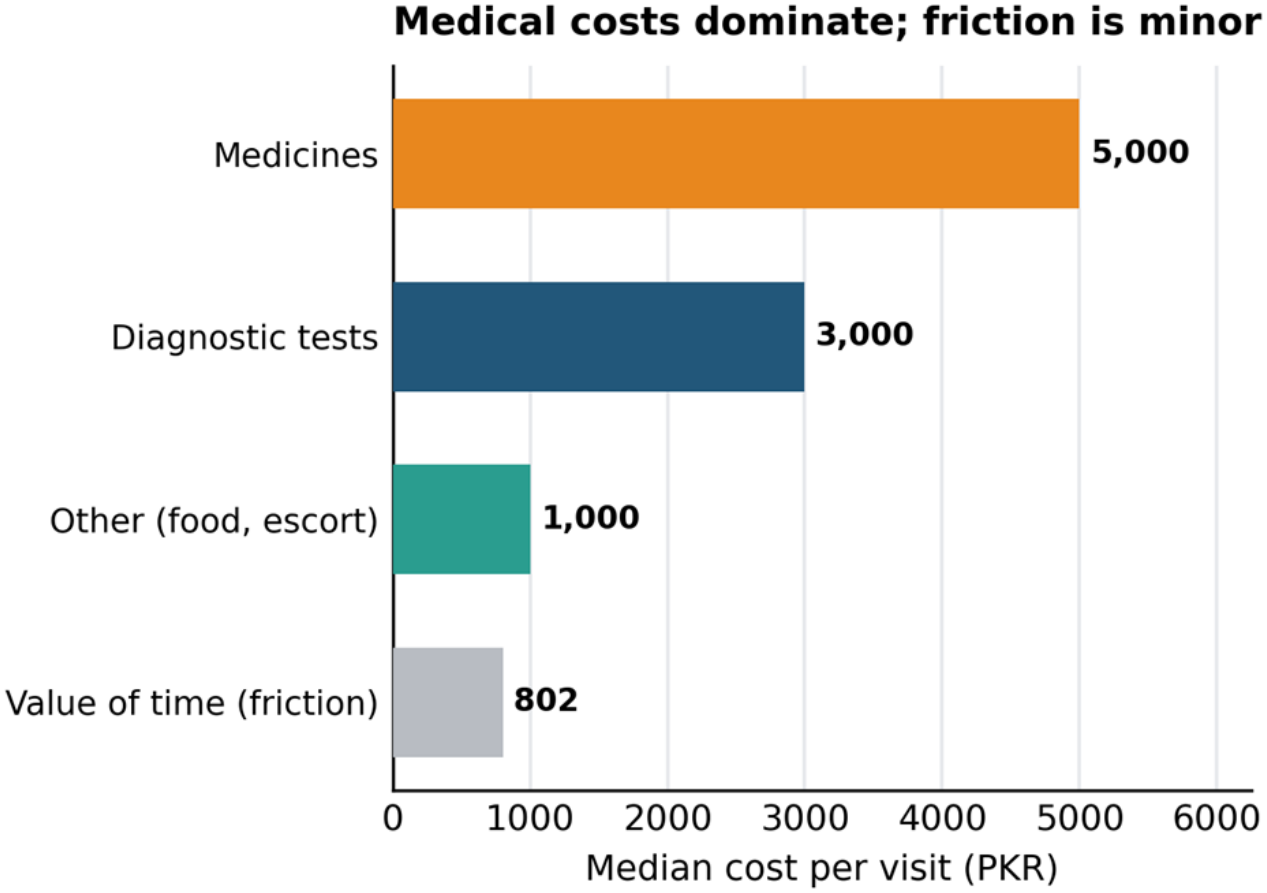
Composition of the median outpatient visit cost. Direct medical out-of-pocket spending (medicines and diagnostic tests) dominates the bill; the monetized value of time spent at the facility (administrative friction) is a small component.

### Determinants of cost

No measured characteristic strongly predicted the size of the bill. In the gamma (log-link) model, none of income, age, sex, education or visit status was significantly associated with OOP cost (all p > 0.25; for income, cost ratio 1.03 per additional PKR 10,000, 95% CI 0.90– 1.16). Median quantile regression agreed, with only age reaching significance (a median increase of about PKR 169 per additional year, p < 0.001; Table 4). The near absence of predictors is itself informative: the bill is roughly uniform in absolute terms, which is precisely why it is regressive once set against unequal incomes.

**Table 4.** Regression models of out-of-pocket cost (n = 234).

| **Predictor** | **Cost ratio (95% CI), GLM** | **beta (95% CI), PKR, median** |
|---|---|---|
| Household income (per +10,000 PKR) | 1.03 (0.90, 1.16) | +343 (−175, +861) |
| Age (per year) | 1.01 (0.99, 1.03) | +169 (+99, +239) |
| Female (vs male) | 0.96 (0.62, 1.49) | +300 (−1,510, +2,110) |
| First visit (vs repeat) | 0.90 (0.52, 1.58) | +1,270 (−1,028, +3,569) |
| Education (per level) | 1.09 (0.93, 1.28) | −294 (−944, +356) |

GLM: generalized linear model, gamma family, log link; cost ratios exponentiated. Median column: quantile (0.5) regression. Only age is significant.

### The financial-aid safety net is invisible

A mechanism exists to protect patients from exactly these costs, yet it reached almost no one. Of 234 respondents, 99.6% were unaware that PIMS operates a financial-aid / fee-waiver programme, and none (0%) had ever applied. The qualitative interviews made the consequence plain: patients described forgoing medicines and tests they could not afford, and proposed, unprompted, that the hospital publicize its support.

> *“Due to finance, I mostly skip buying medicines and tests, because the hospital does not provide them*.*”*
>
> *“Not all diagnostic tests are free, besides being a government hospital*.*”*
>
> *“PIMS should hold seminars to let patients know about the financial-aid system*.*”*

Transport, by contrast, was not a source of hardship: interviewees repeatedly noted that the adjacent Metro bus made reaching the hospital cheap and easy, consistent with the small travel component of the quantitative burden. The friction that patients described was of time and process, long waits and poor guidance, rather than of getting to the facility.

## Discussion

At a public tertiary hospital where care is officially free, a single outpatient visits cost patients a median of PKR 8,300 out of pocket, close to a fifth of median monthly household income, and more once the time cost is added. For three-quarters of patients that one visit crossed the 10% catastrophic-expenditure threshold, and for over a third it crossed 25%. The cost was driven not by fees but by medicines and diagnostic tests that the facility could not supply, obliging patients to buy them privately. This is the central finding: the nominally free public hospital exports its supply gaps onto patients as catastrophic out-of-pocket spending.

The burden is regressive. Because the charges are roughly uniform in absolute terms while incomes are not, the poorest patients spent more than twice the income share of the richest on the same visit, and the Kakwani index confirms statistically significant regressive financing.

This mechanism, flat payments on unequal incomes, is the means by which a service intended to be equitable instead widens inequity, and it is invisible to any analysis that looks only at the rupee number of payments rather than their incidence.

The administrative-friction lens from which this study grew remains relevant but is reframed by the data. Patients did spend a median of five and a half hours per visit and described waiting and mismanagement vividly; yet in monetary terms this friction is small beside the medical bill. The more consequential friction is informational: the near-total unawareness of the financial-aid programme. A safety net that no one knows about cannot catch anyone, and the universal non-use we observed turns a well-intentioned fee-waiver policy into a dead letter. This is an administrative-burden failure of the purest kind, a benefit rendered inaccessible by the learning cost of finding out it exists [10,11].

Our findings sit alongside a large literature documenting high out-of-pocket spending and catastrophic expenditure in Pakistan and comparable settings [2,4,8,9], but add granular, itemized evidence at the level of the individual outpatient visit and apply formal health-financing inequality tools rarely used at facility level.

## Implications

Three implications follow. First, financial protection at public hospitals should be made real: the fee-waiver programme must be actively publicized at the point of care, its application process simplified, and its uptake monitored, so that the poorest patients are not left to purchase essential medicines and tests themselves. Second, the surest way to cut the burden is to close the supply gap, ensuring that essential medicines and basic diagnostics are available free within the facility rather than displaced to private pharmacies and laboratories. Third, routine monitoring at public hospitals should include the out-of-pocket cost and catastrophic-expenditure rate of a visit, not only clinical throughput and satisfaction, so that this regressive burden becomes visible to managers and to the UHC agenda.

## Limitations and future research

Several limitations apply. The study was a single department of a single hospital recruited by convenience, so the estimates are not nationally representative, although the direction of the regressivity is unlikely to be an artefact of sampling. Income was recorded in four broad bands, which compresses measured income inequality and makes the Gini and concentration indices conservative; the regressive direction was robust to winsorizing cost outliers and to the valuation of time. Registration-fee and distance data were too incompletely reported to use, and costs were self-reported and subject to recall, with one extreme medicines value handled by winsorizing and using medians. The catastrophic-expenditure measures compare a single visit against monthly income and so index per-visit intensity rather than annual incidence. The design is cross-sectional and supports description and association, not causal inference. Future work should use multi-site probability samples, capture the full set of out-of-pocket costs over a defined period, and evaluate whether publicizing financial aid and closing medicine and diagnostic supply gaps measurably reduce catastrophic expenditure.

## Conclusion

A visit to a nominally free public tertiary hospital in Pakistan imposes catastrophic and regressive out-of-pocket costs, driven by privately purchased medicines and tests, while the financial-aid programme designed to prevent exactly this hardship is unknown to virtually every patient and used by none. Making financial protection visible and usable, and closing the supply gaps that push costs onto patients, should be treated as central to the country’s universal-health-coverage agenda.

## Data Availability

All relevant data are within the manuscript and its Supporting Information files. The complete de-identified, respondent-level dataset underlying all analyses is provided as S1 Dataset. To minimize the risk of participant re-identification in this small single-site sample, age is reported in bands the dataset contains no direct identifiers. The authors did not have any special access privileges that other researchers would not have.

## Supporting information

**S1 Dataset**. De-identified respondent-level survey data (N = 234) underlying all analyses. Age is reported in bands to minimize the risk of participant re-identification; the dataset contains no direct identifiers.

**S2 Checklist**. STROBE checklist for cross-sectional studies. (DOCX)

**S3 Appendix**. Survey instrument and interview guide. (PDF)

## Acknowledgments

The authors thank the patients who participated and the staff of the PIMS outpatient department.

## Author contributions

Dr Palwasha Awan: Conceptualization, Methodology, Investigation, Data curation, Formal analysis, Writing – original draft, Writing – review & editing. Dr Husoon Ara: Investigation (data collection). Shanzay Awan: Writing – review & editing (critical revision of the manuscript for important intellectual content). Dr Haider Awan: Formal analysis, Writing – review & editing. All authors read and approved the final manuscript and agree to be accountable for the work.

## Data availability

All data underlying the findings are fully available without restriction. The complete de-identified, respondent-level dataset (N = 234) is provided as Supporting Information (S1 Dataset). Age is reported in bands to minimize the risk of participant re-identification, and the dataset contains no direct identifiers. No further data are required to reproduce the analyses reported in the manuscript.

## Use of artificial intelligence

Generative artificial-intelligence assistance (Anthropic Claude) was used to support drafting and reference formatting. The authors reviewed and verified all content and take full responsibility for the work.

